# Alcohol Use Disorder Prediction from Incomplete Survey Data: Deterministic and Uncertainty-Aware Modeling

**DOI:** 10.64898/2026.11.30.26368540

**Authors:** Chenlan Wang, Carla Nathaly Villacís Núñez, Dimah Dera

## Abstract

Alcohol Use Disorder (AUD) is a major public health concern, but large health datasets often contain substantial missing data that can affect predictive performance and model reliability. This study evaluates deterministic and uncertainty-aware machine learning approaches for AUD prediction using incomplete survey data from the All of Us Research Program. We compare deterministic neural networks using mean and K-nearest-neighbor (KNN) imputation, and a Bayesian Neural Network (BNN) using Gaussian imputation and moment propagation. All models achieved test accuracies above 88%, with KNN achieving the highest accuracy at 89%. However, the BNN achieved comparable performance while also quantifying uncertainty in predictions and in the presence of missing information. These results suggest that uncertainty-aware models can provide valuable confidence estimates without sacrificing predictive accuracy, supporting more trustworthy use of machine learning in public health datasets with high levels of missing data.

## 1. INTRODUCTION

Alcohol use disorder (AUD) is a major public health challenge associated with substantial morbidity, mortality, and socioeconomic burden. In 2021, approximately 11% of the U.S. population aged 12 or older had AUD in the previous 12 months [1]. AUD is also associated with psychiatric, medical, and psychosocial comorbidities, making early identification of individuals at elevated risk an important public health goal [1–3]. Predictive models that combine demographic, behavioral, clinical, and socioeconomic information may help identify risk patterns and support earlier intervention.

Machine learning has increasingly been used to analyze large-scale health datasets and predict health outcomes [4].

However, missing or incomplete data remain a major challenge in real-world biomedical datasets. Missing values may arise from participant nonresponse, skipped sensitive questions, inconsistent data collection, survey design, or participant attrition. Conventional approaches, such as complete-case analysis, can simplify modeling but may discard a large proportion of available data and introduce selection bias. Other approaches, including mean imputation, multiple imputation, and machine learning-based imputation, allow incomplete records to be retained but often treat imputed values as fixed and certain [5–7].

Uncertainty quantification (UQ) provides a framework for representing predicted outcomes and the confidence associated with those predictions. In datasets with extensive missingness, UQ-aware methods can model missing features probabilistically and propagate this uncertainty through the prediction pipeline. This is particularly important for public health applications, where overconfident predictions from incomplete data may lead to misleading interpretations. UQ-aware approaches may therefore improve transparency, support risk-aware interpretation, and help identify cases that require additional information or expert review [8, 9].

Despite growing interest in UQ for healthcare machine learning, relatively few studies have examined uncertainty-aware modeling for AUD prediction using large-scale incomplete survey data. Previous work on this All of Us cohort used complete-case analysis and included only participants with complete information across all selected features [10,11]. Although complete-case modeling demonstrated the feasibility of AUD prediction, it relied on only a subset of available participants.

In this study, we examine whether incomplete survey observations can be effectively leveraged to predict alcohol use disorder (AUD) while accounting for uncertainty arising from missing covariates. The All of Us Research Program provides a large and contemporary public health dataset for AUD modeling, but it also presents a substantial missing-data challenge: more than 79% of otherwise eligible samples contain at least one missing feature, and prior complete-case modeling used only a small subset of the available cohort. Using 72,472 participants with non-missing AUD labels from three All of Us survey modules, we compare deterministic neural networks trained with conventional mean and K-nearest-neighbor (KNN) imputation against an uncertainty-aware Bayesian neural network (BNN) that uses Gaussian imputation and moment propagation. This comparison allows us to evaluate whether probabilistically modeling missing covariates improves AUD prediction, or whether its primary value lies in providing complementary measures of prediction confidence and model reliability.

The main contributions of this work are:

1. We characterize the missing-data challenge in the All of Us AUD survey cohort and motivate the limitations of complete-case analysis.
2. We evaluate deterministic neural network models trained on the larger incomplete cohort using mean and KNN imputation.
3. We develop and assess an uncertainty-aware BNN with Gaussian imputation that propagates both missing-feature uncertainty and Bayesian weight uncertainty.
4. We compare deterministic and uncertainty-aware approaches using classification performance, AUD-positive detection, predictive uncertainty, and model reliability.
5. We contextualize the imputation-based neural network results against prior complete-case AUD prediction using a random forest baseline.

These contributions provide practical guidance on when simple deterministic imputation may be sufficient to maximize classification performance, and when uncertainty-aware modeling may add value by identifying less reliable predictions in real-world public health datasets with substantial missingness.

## 2. DATASET

The data were obtained from the All of Us Research Program Registered Tier Dataset (v8), which includes 633,540 enrolled participants. This dataset represents a broad U.S. population and contains demographic information, lifestyle and health survey responses, electronic health records, and physical measurements. Additional data types, including wearable device data and genomic information, are available through secure data tiers, enabling comprehensive population health research [12].

For this study of alcohol use disorder (AUD), data were extracted primarily from survey modules in the All of Us dataset. These surveys were used to capture lifestyle factors, such as tobacco, alcohol, and drug use from the “Lifestyle” module; background characteristics, including demographics and socioeconomic factors from “The Basics” module; and family history of alcohol or substance use disorders from the “Personal and Family Health History” module. These variables were selected to evaluate how behavioral, contextual, and familial factors contribute to individual susceptibility to AUD. Further details, including survey question labels and brief descriptions, are provided in [11].

Consistent with prior studies [10, 11], a total of 31 factors, or features, were considered in this analysis. After preprocessing, all 31 features were retained for analysis and prediction; additional preprocessing details are described in [10]. Both prior studies [10, 11] included only samples with complete information across all 31 factors.

There are a total of 13,261,266 records in “The Basics” survey, 7,959,192 records in the “Lifestyle” survey, and 195,367 records in the “Personal and Family Health History” survey. The number of participants who completed all three surveys is 151,574. In the current study, we allow missing values in the input features but require non-missing labels for the alcohol use disorder (AUD) outcome. Applying this criterion reduces the eligible cohort from 151,574 to 72,472 participants.

In the prior work [10], the final analytic cohort included 15,090 participants, each of whom had complete information for all 31 factors. However, this complete-case cohort represents only 9.96% of the 151,574 participants who completed all three surveys, or 20.82% of the 72,472 participants with non-missing AUD labels. In other words, the prior work excluded a substantial proportion of potentially informative participants due to missing values in one or more input features. In this work, we aim to leverage participants with missing input features rather than restricting the analysis to complete cases only. By incorporating incomplete observations while retaining only participants with valid AUD outcome labels, we seek to develop a more robust model for predicting and understanding alcohol use disorder.

## 3. METHOD

We evaluate two neural network strategies for AUD prediction from incomplete survey covariates. The first strategy used an uncertainty-aware Bayesian neural network (BNN) that represents missing features probabilistically and propagates uncertainty through the classifier. The second strategy used deterministic neural networks trained after conventional single-value imputation, using either feature-wise mean imputation or KNN imputation with *k* = 5. All imputation and preprocessing parameters were estimated from the training set only and then applied to the validation and test sets to avoid data leakage. The framework is shown in Fig. 1.

**Fig. 1.**
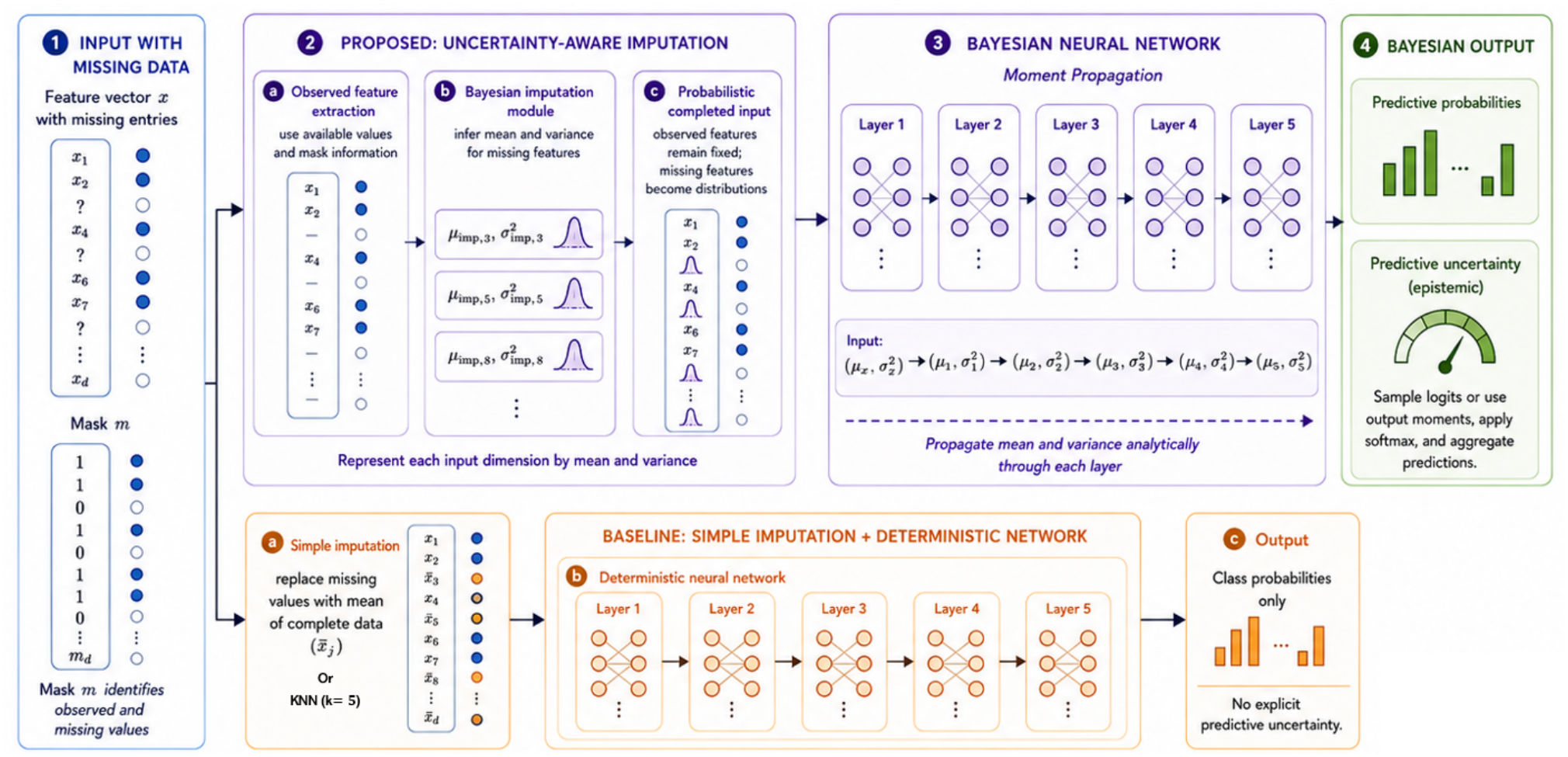
Overview of the proposed uncertainty-aware imputation and AUD prediction framework compared to deterministic imputation. The uncertainty-aware pathway represents missing features as Gaussian distributions with learned means and variances, propagates missing-feature uncertainty and Bayesian weight uncertainty through the BNN using moment propagation, and outputs both AUD class probabilities and predictive uncertainty. The deterministic pathway replaces missing values with the mean or via KNN imputation and trains a standard neural network that outputs class probabilities without explicit uncertainty estimates.

Model performance is evaluated using overall accuracy and class-specific precision, recall, and F1-score. Because AUD-positive participants represented the minority class, we emphasized AUD-positive recall and F1-score in addition to overall accuracy.

### 3.1. Bayesian Neural Network with Gaussian Imputation and Moment Propagation

To predict AUD from incomplete covariates while quantifying uncertainty, we use a Bayesian neural network (BNN) with Gaussian feature imputation and moment propagation [13]. For each sample, a binary missingness mask indicates which features are observed and which are missing. Observed features are treated as known values with near-zero variance, whereas missing features are modeled as latent Gaussian variables whose means and variances are estimated by an imputation module conditioned on the observed features and missingness mask. This produces an input distribution, rather than a single completed feature vector, allowing uncertainty from missing covariates to be propagated through the classifier.

The BNN consists of five fully connected Bayesian hidden layers with widths of 60, 120, 200, 300, and 400 neurons, each followed by a ReLU activation. Bayesian weights and biases are represented using approximate Gaussian variational posteriors. Using moment propagation, each layer analytically propagates activation means and diagonal variances, carrying both imputation uncertainty and Bayesian weight uncertainty to the output logits. The final layer produces a Gaussian approximation over the class logits, and class probabilities are estimated by Monte Carlo sampling from this logit distribution followed by softmax averaging.

Model training is performed using an evidence lower bound (ELBO) objective consisting of an expected cross-entropy term and a Kullback–Leibler (KL) divergence regularization term that encouraged posterior weight distributions to remain close to Gaussian priors. To improve training stability, the KL contribution was gradually increased using a warm-up schedule during the initial training epochs. During inference, class probabilities were estimated by sampling from the output logit distribution and averaging the resulting softmax predictions. Predictive uncertainty was quantified by propagating the diagonal variational covariance through the network to the final class probability distribution, with higher variance indicating lower confidence.

To enable AUD prediction with incomplete covariates, we use an uncertainty-aware Bayesian neural network (BNN) that combines Gaussian feature imputation with moment propagation [13]. For each sample **x**_*i*_ ∈ ℝ^*d*^, a binary mask **m**_*i*_ indicates whether each feature is observed or missing, allowing the model to distinguish true observed values from placeholder-filled missing entries. Observed features are treated as known and assigned near-zero variance, while missing features are modeled as latent Gaussian variables through an imputation module, 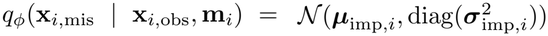 The resulting input mean and variance are passed to the BNN, where Bayesian weights and biases are represented by approximate Gaussian variational posterior distributions.

By adopting the moment propagation framework, each layer analytically propagates the variational mean and variance, so uncertainty from missing-feature imputation and Bayesian weight uncertainty is carried through the network to the output logits. ReLU activations are handled using the first-order approximation of the propagated moment, and the final output layer produces a Gaussian approximation over class logits. Class probabilities are estimated by Monte Carlo sampling from this logit distribution, followed by a softmax operation. The model is trained by minimizing a negative evidence lower bound consisting of an expected cross-entropy loss and a KL-divergence regularization term for the Bayesian weights, with KL warm-up used during early training.

For incomplete-data training, an additional Gaussian negative log-likelihood imputation loss is introduced using artificial masking of observed features, encouraging the imputer to learn both accurate feature means and calibrated variances. The final training objective is ℒ _missing_ = ℒ_CE_ + *β*(*t*) ℒ _KL_ + *λ*_imp_ ℒ_imp_. After training, predictive uncertainty is the propagated diagonal covariance of the predictive distribution, with higher variance values indicating lower confidence. Thus, unlike deterministic imputation methods that treat filled-in values as fixed and known, the proposed approach propagates uncertainty from missing covariates through the classifier and identifies AUD predictions that may be unreliable due to incomplete or difficult-to-reconstruct input information.

### 3.2. Deterministic Neural Network with Mean and KNN Imputation

A deterministic neural network was implemented as a baseline for comparison with the uncertainty-aware BNN. The model used a standard feed-forward architecture with fully connected hidden layers followed by ReLU activations and dropout regularization. Unlike the BNN, the deterministic network used fixed-point estimate weights and produced a single softmax probability vector for each sample:

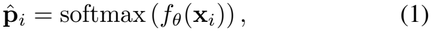

where *f*_*θ*_(*·*) denotes the deterministic neural network and *θ* represents its trainable parameters.

For incomplete samples, missing values were handled using deterministic single-imputation strategies. Two imputation methods were considered: mean imputation and K-nearest-neighbor imputation with *k* = 5. All imputation and preprocessing parameters were estimated using only the training data and were then applied to the validation and test sets to avoid data leakage.

For mean imputation, the mean *µ*_*j*_ and standard deviation *s*_*j*_ of each feature *j* were estimated from the training data. Missing entries were replaced by the corresponding training-set feature mean:

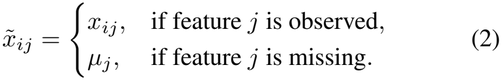

The imputed data were then standardized using the training-set statistics:

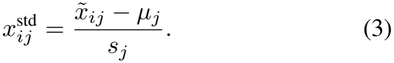

Under this procedure, imputed missing values become zero in standardized space, since

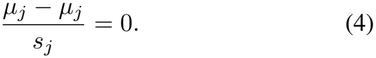

Therefore, zeros in the standardized input correspond to training-set mean imputation rather than explicit zero imputation.

In addition to mean imputation, K-nearest-neighbor imputation was performed with *k* = 5. For each sample with missing values, the five nearest samples were identified based on the observed feature values. Each missing feature was then imputed using the average value of that feature among the nearest neighbors for which the feature was observed:

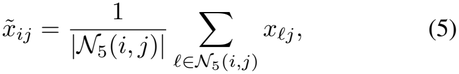

where *N*_5_(*i, j*) denotes the set of nearest neighbors of sample *i* with observed values for feature *j*. After KNN imputation, features were standardized using the same training-set means *µ*_*j*_ and standard deviations *s*_*j*_.

Both mean imputation and KNN imputation provide deterministic single-value replacements for missing entries. As a result, these approaches do not explicitly model uncertainty in the imputed values.

The deterministic model was trained using the categorical cross-entropy loss:

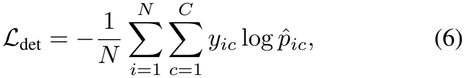

where *y*_*ic*_ is the true class indicator and 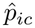 is the predicted probability for class *c*. This deterministic baseline, therefore, provides a direct comparison to the BNN by using conventional deterministic prediction together with single-value imputation strategies, namely mean imputation and KNN imputation with *k* = 5, without propagating uncertainty from the missing values.

The illustration of the models used in our work is shown in Figure 1.

## 4. RESULTS

Across the three imputation-based neural network models, the deterministic models with mean and KNN imputation performed similarly, achieving test accuracies of 89.07% and 89.14%, respectively. The KNN-imputed model showed the strongest AUD-positive performance, with precision of 0.8469, recall of 0.4403, and F1-score of 0.5794, slightly exceeding the mean-imputed model. The Bayesian neural network with Gaussian imputation achieved a slightly lower accuracy of 88.76%, with AUD-positive precision of 0.8444, recall of 0.4143, and F1-score of 0.5559. Overall, the deterministic models modestly outperformed the Bayesian model, although all models showed limited AUD-positive recall, indicating that many true AUD-positive cases were classified as AUD-negative. Details are shown in Table 1.

**Table 1.** Prediction performance by model and imputation method.

| **Model** | **Imputation** | **Class** | **Precision** | **Recall** | **F1-score** | **Support** | **Accuracy** |
|---|---|---|---|---|---|---|---|
| BNN | Gaussian | AUD_no | 0.8915 | 0.9844 | 0.9356 | 6017 | 0.8876 |
|  |  | AUD_yes | 0.8444 | 0.4143 | 0.5559 | 1231 |  |
| Deterministic NN | Mean | AUD_no | 0.8955 | 0.9830 | 0.9373 | 6017 | 0.8907 |
|  |  | AUD_yes | 0.8414 | 0.4395 | 0.5774 | 1231 |  |
| Deterministic NN | KNN | AUD_no | 0.8957 | 0.9837 | 0.9377 | 6017 | 0.8914 |
|  |  | AUD_yes | 0.8469 | 0.4403 | 0.5794 | 1231 |  |

Compared with the prior complete-case random forest analysis using only approximately 20% of the data, which achieved about 82% accuracy [10], all imputation-based neural network models improved overall performance. Test accuracy increased by about 7 percentage points for the deterministic models and reached 88.76% for the Bayesian model. AUD-positive recall also improved relative to the prior random forest recall of 0.32, reaching 0.4395 for mean imputation, 0.4403 for KNN imputation, and 0.4143 for the Bayesian model. These results suggest that retaining incomplete observations through imputation improves prediction compared with complete-case analysis, although further threshold tuning or class imbalance strategies may be needed to improve AUD-positive detection.

Figs 2 and 3 show the training accuracy and loss for the evaluated models. The deterministic neural networks with KNN and mean imputation exhibit nearly identical convergence behavior, rapidly reaching approximately 0.89 accuracy within the first few epochs and converging to about 0.90 with a final loss near 0.26. In contrast, the fully imputed Bayesian neural network starts with lower accuracy and higher loss but improves steadily, reaching approximately 0.89 accuracy and a final loss near 0.31. Overall, the deterministic models converge faster and achieve slightly better training performance, while the minimal difference between KNN and mean imputation indicates limited sensitivity to the selected imputation strategy in this setting.

**Fig. 2.**
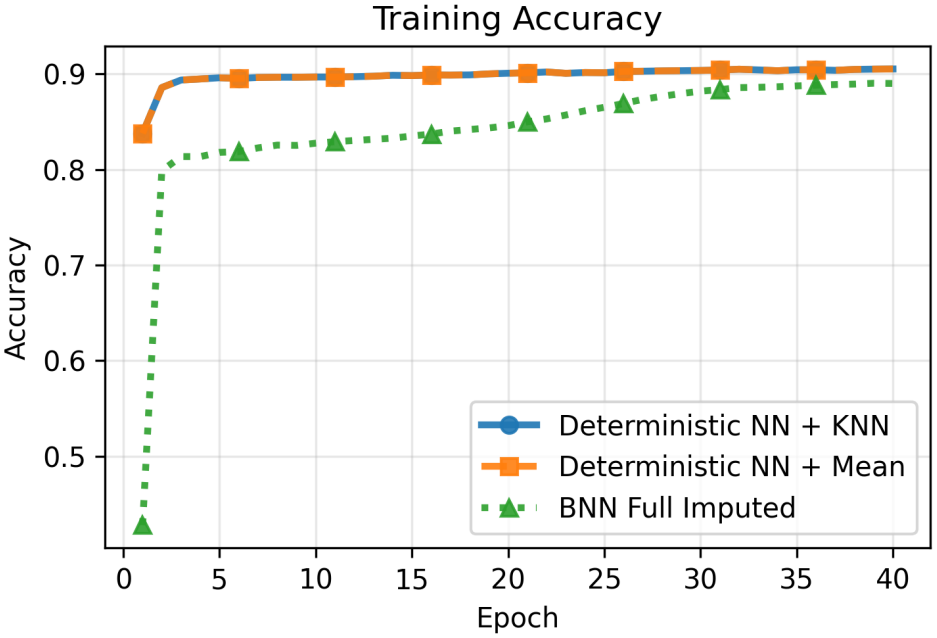
Training accuracy from all three Neural Network models.

**Fig. 3.**
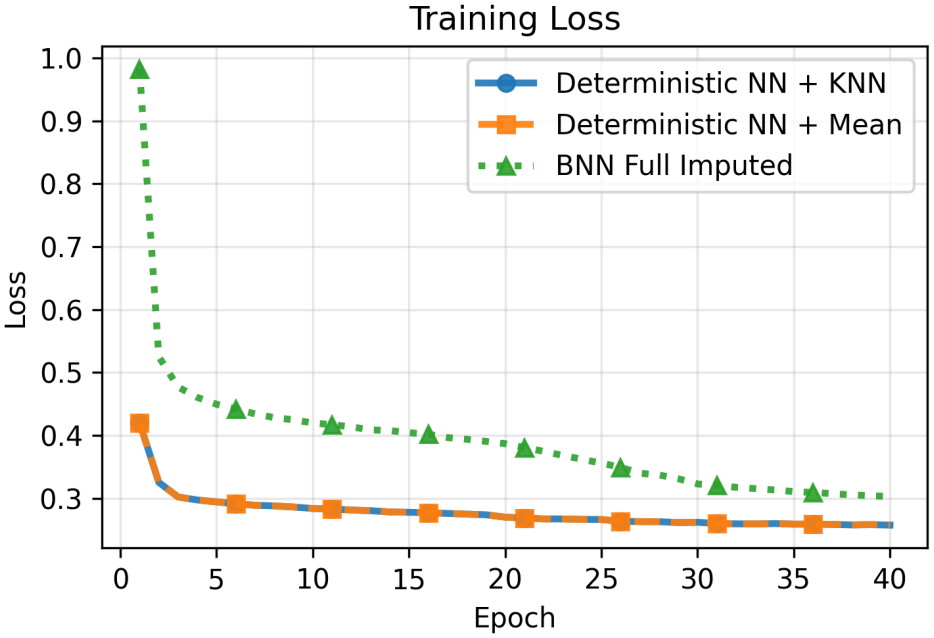
Training loss from all three Neural Network models.

To evaluate the uncertainty-aware behavior of the BNN under missingness, we examined predictive entropy and AUROC on the missing-aware validation set. Predictive entropy was used to quantify the model’s uncertainty in its class-probability outputs, with the maximum possible entropy for binary classification given by log(2) *≈*0.693. Across training epochs, the BNN’s mean predictive entropy remained stable at approximately 0.45, well below the maximum binary entropy. This indicates that the model did not behave as if the missing-aware validation samples were completely ambiguous or equivalent to random guessing. At the same time, the entropy was clearly above zero, showing that the model still expressed meaningful uncertainty when making predictions from incomplete features.

The missing-aware AUROC curve further supports this interpretation. The AUROC using p(AUD=‘yes’), corresponding to the AUD-positive class, remained consistently above the random-ranking baseline of 0.5 throughout training and reached a best value of approximately 0.749. This suggests that the BNN preserved useful discriminatory information under missing-data conditions. The diagnostic AUROC using p(AUD=‘no’) remained below 0.5, as expected given that it is inversely related to the class-1 scoring direction in this binary setting.

Together, these results suggest that the BNN offers an advantage beyond classification accuracy. Under missingness, it not only maintained meaningful ranking performance, as reflected by the missing-aware AUROC, but also provided interpretable confidence information through predictive entropy. but also provided interpretable confidence information through predictive entropy. The stable entropy curve below log(2) indicates that the model retained predictive signal despite incomplete features, while the nonzero entropy confirms that it appropriately represented uncertainty rather than producing overconfident deterministic predictions.

## 5. DISCUSSION AND CONCLUSION

In this study, we evaluated imputation-based neural network models for predicting AUD from incomplete survey data in the All of Us research program. Deterministic neural networks with mean and KNN imputation achieved the highest performance, reaching approximately 89% accuracy and outperforming a previously reported complete-case random forest model while utilizing a substantially larger portion of the available data. Although the Bayesian neural network achieved slightly lower classification performance, with an accuracy of 88.76%, it provided an important advantage by quantifying predictive uncertainty and supplying confidence information for predictions made under missing-data conditions. Across all models, recall for the AUD-positive class remained relatively low, indicating that a considerable proportion of true AUD-positive cases were not identified. Overall, these findings suggest that retaining incomplete observations through imputation can improve AUD prediction compared with complete-case analysis, while uncertainty-aware Bayesian approaches offer a promising framework for developing more trustworthy predictive models for public health datasets with substantial missingness.

## Data Availability

All data produced are available online at the All of Us research program workbench titled"Alcohol Use Disorder Workspace" under two of the coauthors: Chenlan Wang and Carla Nathaly Villacis Nunez

https://www.researchallofus.org/research-project-directory/?snapshot=93075

## Acknowledgments

This work was made possible by the contributions of participants in the All of Us Research Program. We further acknowledge the National Institutes of Health for granting access to the data resources utilized in this study. This project is partially supported by Schmidt Sciences through the UQ Incubator Community Initiative at the University of Michigan.

## REFERENCES

[1] Henry R Kranzler, “Overview of alcohol use disorder,” American Journal of Psychiatry, vol. 180, no. 8, pp. 565–572, 2023.

[2] Tessa Carr, Carolin Kilian, Laura Llamosas-Falcón, Yachen Zhu, Aurélie M. Lasserre, Klajdi Puka, and Charlotte Probst, “The risk relationships between alcohol consumption, alcohol use disorder and alcohol use disorder mortality: A systematic review and meta-analysis,” Addiction, vol. 119, no. 7, pp. 1174–1187, 2024.

[3] K. Witkiewitz, R. Z. Litten, and L. Leggio, “Advances in the science and treatment of alcohol use disorder,” Science Advances, vol. 5, no. 9, p. eaax4043, 2019.

[4] Kamal Taha, “Machine learning in biomedical and health big data: a comprehensive survey with empirical and experimental insights,” Journal of Big Data, vol. 12, no. 1, p. 61, Mar 2025.

[5] Fengzong Gong, Ye Xia, Zirui Ling, Fidel Lozano, and Tiantao He, “Bayesian deep learning based bridge condition assessment considering uncertainty quantification of missing data,” Engineering Structures, vol. 348, p. 121753, 2026.

[6] Siqi Wu, Richard M Jacques, and Stephen J Walters, “How is missing data handled in cluster randomized controlled trials? a review of trials published in the nihr journals library 1997–2024,” Clinical Trials, vol. 23, no. 1, p. 75–84, 2026.

[7] Wenhao Zheng, Jun Li, Hong Hao, and Gao Fan, “Missing data imputation for structural health monitoring using unsupervised domain adaptation and pretraining techniques,” Engineering Structures, vol. 328, p. 119694, 2025.

[8] Edmon Begoli, Tanmoy Bhattacharya, and Dimitri Kusnezov, “The need for uncertainty quantification in machine-assisted medical decision making,” Nature Machine Intelligence, vol. 1, no. 1, p. 20–23, 2019.

[9] Silvia Seoni, Vicnesh Jahmunah, Massimo Salvi, Prabal Datta Barua, Filippo Molinari, and U Rajendra Acharya, “Application of uncertainty quantification to artificial intelligence in healthcare: A review of last decade (2013–2023),” Computers in Biology and Medicine, vol. 165, p. 107441, 2023.

[10] Chenlan Wang, Gaojian Huang, Yue Luo, and Weihua Zhou, “Enhanced insights into alcohol use disorder from lifestyle, background, and family history in a large-scale machine learning study,” medRxiv, p. 2026–03, 2026.

[11] Chenlan Wang, Gaojian Huang, and Yue Luo, “Assessing alcohol use disorder: Insights from lifestyle, background, and family history with machine learning techniques,” in Proceedings of the International Symposium on Human Factors and Ergonomics in Health Care. SAGE Publications Sage CA: Los Angeles, CA, 2025, vol. 14, p. 16–20.

[12] The All of Us Research Program Genomics Investigators, “Genomic data in the all of us research program,” Nature, vol. 627, p. 340–346, 2024.

[13] Dimah Dera, Nidhal Carla Bouaynaya, Ghulam Rasool, Roman Shterenberg, and Hassan M. Fathallah-Shaykh, “PremiUm-CNN: Propagating uncertainty towards robust convolutional neural networks,” IEEE Transactions on Signal Processing, vol. 69, p. 4669–4684, 2021.

